# Does RT-dPCR Assay Choice Matter for Influenza A Virus Detection in Wastewater?

**DOI:** 10.64898/2026.12.22.26371282

**Authors:** Warish Ahmed, Christelle Schang, Sudhi Payappat, Todd Wightman, Metasebia Gebrewold, Jake Gazeley, Monica Nolan, Melody Lau, Paul Monis

**Author notes:** **Corresponding author.** Warish Ahmed.

## Abstract

Wastewater surveillance offers an independent population-based approach to tracking influenza A virus (IAV) circulation, but reliable detection and quantification depends partly on the molecular assays used. This study investigated whether assay choice influences IAV detection and quantification in wastewater under operational surveillance conditions. Three published RT-dPCR assays targeting the matrix gene (Ward, modified Whiley and Sloots, and US CDC) were evaluated using 113 wastewater samples collected from 21 wastewater treatment plants across Queensland, New South Wales and South Australia. All three assays were tested on the same samples within each participating laboratory, alongside an in-silico assessment of their compatibility with contemporary H3N2 and H1N1 sequences circulating in Oceania during 2026. Detection frequencies differed substantially: the US CDC assay detected IAV in 82.3% of samples, followed by the modified Whiley and Sloots assay (76.1%) and Ward assay (44.2%). Quantitative measurements were different among assays, despite generally strong positive correlations. The modified Whiley and Sloots assay showed the highest sequence compatibility, illustrating that primer-probe matching alone did not predict detection frequency in wastewater. These findings demonstrate that assay selection can influence wastewater IAV surveillance results. In addition to in-silico assessment of primer and probe compatibility with circulating viral strains, we recommend evaluating molecular assays using field wastewater samples processed through the complete analytical workflow before their adoption or replacement in surveillance programmes. This helps determine whether sequence mismatches translate into meaningful reductions in field performance, avoiding unnecessary assay replacement and the associated costs of revalidating assay limits of detection (ALOD) and quantification (ALOQ).

## Introduction

Influenza A (IAV) and influenza B (IBV) viruses are important human respiratory pathogens that cause substantial seasonal morbidity and mortality worldwide and place considerable pressure on healthcare systems (Iuliano et al., 2018; WHO, 2025). Seasonal influenza activity is characterised by temporal and geographic variation, with the timing and magnitude of epidemics differing between communities and seasons (Lam et al., 2020). Influenza A viruses pose a significant pandemic threat, particularly through the emergence of novel strains from animal reservoirs, while seasonal influenza continues to impose a substantial global public health burden (WHO, 2024a; WHO, 2024b). Influenza viruses also undergo continual genetic and antigenic change, necessitating ongoing surveillance to monitor circulating strains to inform public health preparedness, clinical management, and vaccination strategies (Petrova and Russell, 2018; Han et al., 2023; WHO, 2026). Timely and reliable surveillance is therefore an important component of influenza preparedness (Hammond et al., 2022). Influenza surveillance predominantly relies on clinical and laboratory-based systems, including case notifications, syndromic surveillance, monitoring cases reported by clinics, hospitalisations surveillance, and laboratory-confirmed case reporting (Kelly et al., 2009; WHO, 2024a).

These systems provide important information on influenza circulation in the community but can be influenced by healthcare-seeking behaviour, access to healthcare, testing practices, and changes in surveillance intensity (Hammond et al., 2022). Consequently, clinical surveillance may not fully capture the extent or timing of influenza circulation within a population. Wastewater surveillance has emerged as an independent source of population-level information on pathogen circulation that does not rely on individual healthcare-seeking and diagnostic testing (Medema et al., 2020; Hart and Halden, 2020). Increasing evidence has demonstrated the potential utility of wastewater surveillance for respiratory viruses, including IAV and IBV (Ahmed et al., 2023; Boehm et al., 2023; DeJonge et al., 2023).

The Australian National Wastewater Surveillance Program (NWSP) has incorporated IAV and IBV monitoring alongside other respiratory pathogens, including SARS-CoV-2 and respiratory syncytial virus (RSV) as well as poliovirus (<u>National Wastewater Surveillance Program | Australian Centre for Disease Control</u>). Wastewater surveillance can potentially provide an independent population-level indicator of IVs circulating in the community and complement established clinical surveillance systems (Ahmed et al., 2023; DeJonge et al., 2023; Boehm et al., 2024). However, interpretation of wastewater influenza measurements requires consideration of the biological, environmental, and analytical factors that influence the detection and quantification of viral particles and their genetic materials (Ahmed et al., 2023; Boehm et al., 2023).

Unlike enteric viruses, IVs are primarily respiratory pathogens. Their presence in wastewater is thought to result from shedding through respiratory secretions, saliva, sputum, swallowed respiratory secretions subsequently excreted in feces. and other bodily fluids, as well as the disposal of contaminated materials (Lowry et al., 2023). Empirical studies have shown that IV concentrations in wastewater are generally low and variable, consistent with the shedding characteristics of these primarily respiratory pathogens (Mercier et al., 2022; Ahmed et al., 2023).

This variability may also be influenced by the limited contribution of respiratory secretions to wastewater, dilution within the sewer network, potential degradation of viral RNA during wastewater transport and storage, and variable recovery of viral nucleic acid during sample processing (Lowry et al., 2023; Zhang et al., 2024). Collectively, these factors make assay performance particularly important for wastewater surveillance, where target concentrations often approach the assay limit of detection (ALOD). Reverse transcription quantitative PCR (RT-qPCR) is widely used for IV detection and quantification in wastewater (Mercier et al., 2022; Ahmed et al., 2023; Boehm et al., 2023). The performance of RT-qPCR assays depends on several factors, including the relevance of primer and probe sequences to circulating strains, target gene selection, amplification efficiency, fluorescence chemistry, cycling conditions, and the analytical platform used (Bustin et al., 2009; Taylor et al., 2019).

Consequently, assays targeting the same virus may differ in their ability to detect and quantify it because they target different genes or genomic regions. Even when assays target the same gene, they may target different regions that vary in sequence conservation among circulating viral strains (Kraft, 2018). This is particularly relevant for IVs, which continually change genetically through mutations and, when different strains infect the host cell, can exchange genome segments, leading to genetic differences among circulating strains (Petrova and Russell, 2018). An RT-qPCR assay that performs comparably to another assay when tested using control materials, such as cultured virus or synthetic gene fragments (gBlocks), may not perform equally well when detecting genetically diverse IAV strains circulating in the community (Chutinimitkul et al., 2010).

These considerations were particularly relevant during the initial phase of the Australian NWSP, when IAV measurements were generated by three jurisdictional laboratories (Laboratory A, Laboratory B, and Laboratory C) in Queensland, New South Wales, and South Australia, respectively. Each laboratory analysed wastewater samples from multiple wastewater treatment plants (WWTPs) within its jurisdiction, covering both urban and regional catchments. During routine comparisons of wastewater results with clinical IAV surveillance data, public health units in two jurisdictions observed that the wastewater IAV patterns did not appear to align with clinical surveillance trends. These observations raised concerns that the RT-qPCR assay in use might not be detecting currently circulating IAV strains effectively, potentially contributing to the observed discrepancies between wastewater and clinical surveillance trends and prompted further investigation of whether assay choice could contribute to these differences.

To evaluate this question under operationally relevant conditions, we compared three published IAV assays in use by participating laboratories within the NWSP, using wastewater samples with naturally occurring IAV rather than wastewater seeded control material. Importantly, all three assays were tested in parallel on the same samples within each participating laboratory and on the same RT-dPCR platform, while retaining each laboratory’s established upstream sample-processing workflow. Assay comparisons were conducted using samples processed through each laboratory’s established workflow, with RT-dPCR used for quantification. Comparisons were conducted using the same extracts, either in parallel at the time of extraction or retrospectively using stored extracts.

This design enabled paired within-sample comparison of the assay performance across three independent laboratory settings and allowed assessment of both low-level detection and quantitative comparability. The three laboratories evaluated these assays using wastewater samples from their respective jurisdictions, enabling direct comparison of assay performance on the same samples within each jurisdiction. By combining empirical wastewater testing with in-silico assessment of primer/probe comparability, the study provided evidence relevant to assay selection, harmonisation, improved the interpretation of IAV wastewater surveillance data, and informed efforts to improve the comparability and reliability of IAV surveillance.

## Materials and methods

### Study design and wastewater sampling

Three laboratories participating in the AUS-SWEEP (Australian Surveillance of Wastewater for Endemic and Epidemic Pathogens) collaboration contributed wastewater IAV analysis data: Laboratory A in Queensland (QLD), Laboratory B in New South Wales (NSW), and Laboratory C in South Australia (SA). Influent wastewater samples were collected from WWTPs representing both urban and regional catchments across QLD, NSW and SA. A total of 113 naturally occurring wastewater samples were collected from 21 WWTPs across the three jurisdictions: 30 samples from nine WWTPs in QLD, 34 samples from six WWTPs in NSW, and 49 samples from six WWTPs in SA. Sampling periods differed by jurisdictions, spanning 10/06/2026 to 12/08/2026 in QLD, 22/07/2026 to 15/08/2026 in NSW, and 30/06/2026 to 01/09/2026 in SA. Samples were not seeded with IAV control material. At each sampling event, WWTP operators collected 24-h composite influent wastewater samples. Two 250-mL aliquots were transported to the participating laboratory in insulated eskies containing chilled ice blocks. Samples were not exchanged between laboratories and each participating laboratory analysed samples from its relevant jurisdiction using all three IAV RT-dPCR assays; consequently, the study was designed to evaluate inter-assay comparability across three laboratory workflows rather than direct inter-laboratory reproducibility.

### Wastewater sample processing and nucleic acid extraction

Wastewater samples from all three laboratories were concentrated using an adsorption–extraction (AE) method based on Ahmed et al. (2000), with laboratory-specific modifications summarised in Table 1. Each laboratory processed 50 mL of influent wastewater without prior centrifugation before concentration. Murine hepatitis virus (MHV) was added to untreated wastewater samples as a process control to assess overall method recovery, including virus concentration and nucleic acid extraction. Although the overall concentration approach was similar across laboratories, sample pre-treatment and membrane selection differed. Laboratory A amended wastewater with MgCl_₂_ to a final concentration of 25 mM, whereas Laboratories B and C acidified samples using 2 N HCl to a final pH of 3–4. Virus adsorption was performed using negatively charged membranes, with Laboratory A using a 47-mm, 0.45-µm mixed cellulose ester (MCE) membrane, Laboratory B using a 90-mm, 0.45-µm MCE membrane, and Laboratory C using a 47-mm, 0.45-µm polyethersulfone (PES) membrane.

**Table 1:**
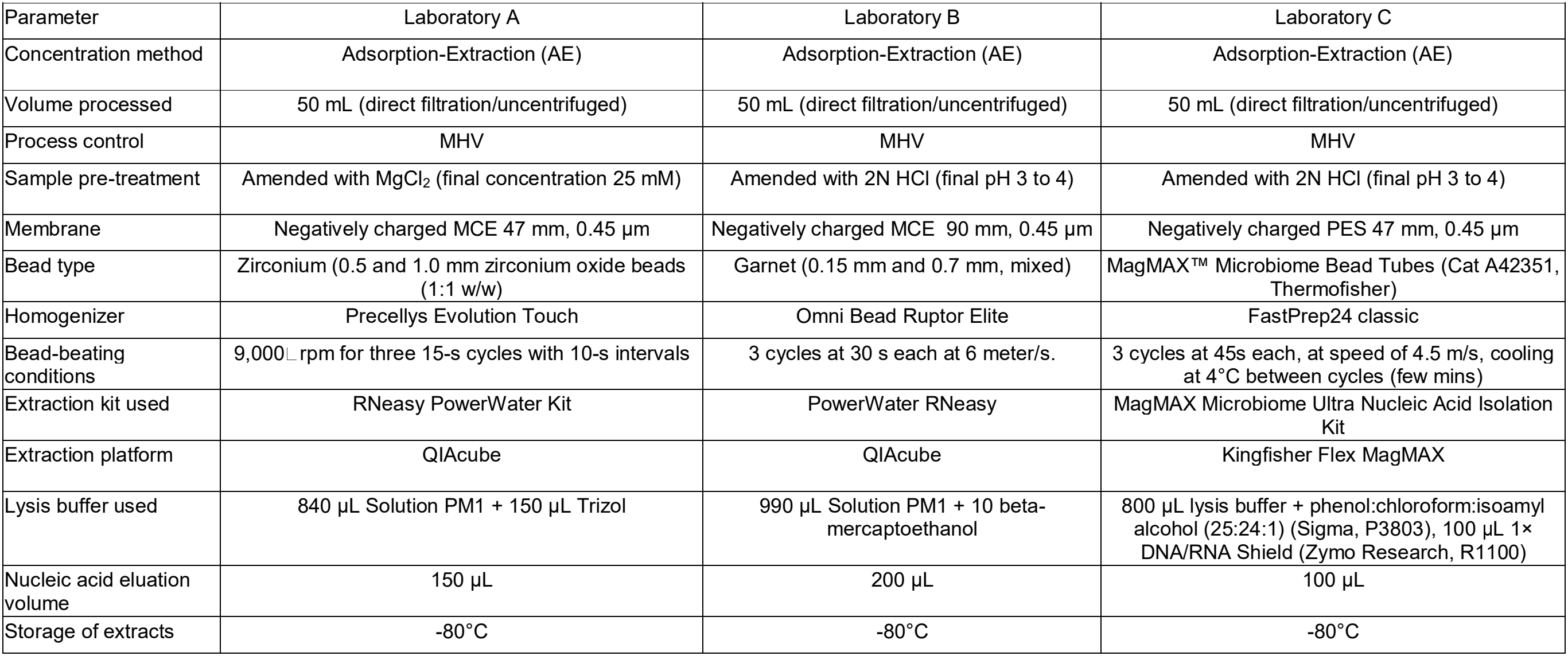
Wastewater sample processing and nucleic acid extraction procedures used by the participating laboratories.

**Table 2:** Detection frequency of IAV in wastewater samples.

| Laboratories | No. of detection /No of samples tested (%) |  |  |
|  | Ward assay | Modified Whiley and Sloots assay | US CDC assay |
|---|---|---|---|
| Laboratory A | 13/30 (43.3) | 21/30 (70.0) | 26/30 (86.7) |
| Laboratory B | 14/34 (41.2) | 33/34 (97.0) | 34/34 (100) |
| Laboratory C | 23/49 (46.9) | 32/49 (65.3) | 33/49 (67.3) |
| All laboratories | 50/113 (44.2) | 86/113 (76.1) | 93/113 (82.3) |

**Table 3:**
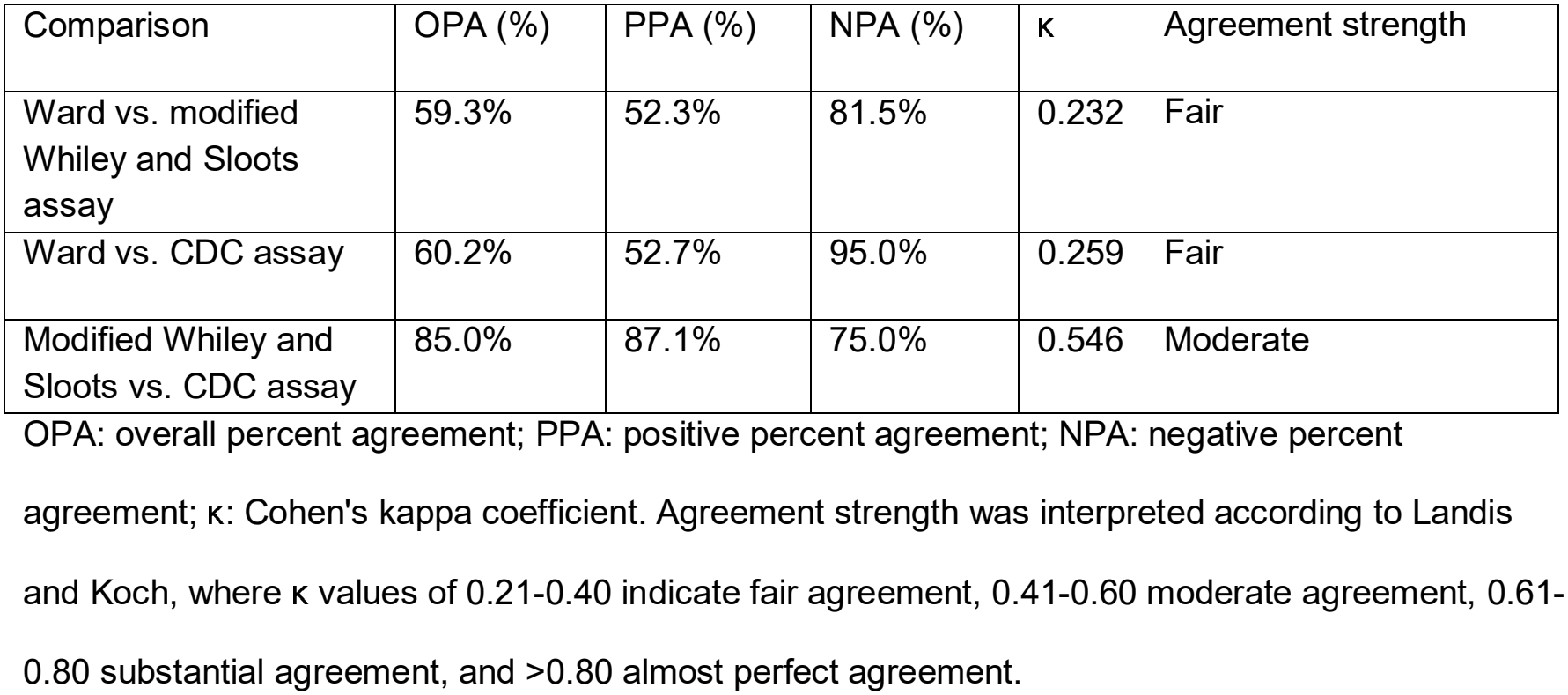
Qualitative agreement between the Ward, modified Whiley and Sloots, and CDC influenza A virus (IAV) RT-qPCR assays based on presence/absence detection in wastewater samples.

| Comparison | OPA (%) | PPA (%) | NPA (%) | κ | Agreement strength |
|---|---|---|---|---|---|
| Ward vs. modified Whiley and Sloots assay | 59.3% | 52.3% | 81.5% | 0.232 | Fair |
| Ward vs. CDC assay | 60.2% | 52.7% | 95.0% | 0.259 | Fair |
| Modified Whiley and Sloots vs. CDC assay | 85.0% | 87.1% | 75.0% | 0.546 | Moderate |

OPA: overall percent agreement; PPA: positive percent agreement; NPA: negative percent agreement; κ: Cohen's kappa coefficient. Agreement strength was interpreted according to Landis and Koch, where κ values of 0.21-0.40 indicate fair agreement, 0.41-0.60 moderate agreement, 0.61-0.80 substantial agreement, and >0.80 almost perfect agreement.

Following sample concentration, membrane containing adsorbed viral material was subjected to bead beating to facilitate disruption of viral particles and release of nucleic acids. The laboratories used different bead materials and homogenisation conditions. Laboratory A used a 1:1 (w/w) mixture of 0.5- and 1.0-mm zirconium oxide beads and a Precellys Evolution Touch at 9,000 rpm for three 15-s cycles with 10-s intervals between cycles. Laboratory B used mixed 0.15- and 0.7-mm garnet beads and an Omni Bead Ruptor Elite, with three 30-s cycles at 6 m/s. Laboratory C used MagMAX Microbiome Bead Tubes containing a proprietary bead mixture and a FastPrep24 Classic, with three 45-s cycles at 4.5 m/s, and cooling at 4°C between cycles.

Nucleic acids were extracted using the RNeasy PowerWater Kit in Laboratories A and B and the MagMAX Microbiome Ultra Nucleic Acid Isolation Kit in Laboratory C. Extraction was performed using the QIAcube platform in Laboratories A and B and the KingFisher Flex automated extraction system in Laboratory C. Lysis chemistry also differed among laboratories. Laboratory A used 840 µL Solution PM1 and 150 µL TRIzol, whereas Laboratory B used 990 µL Solution PM1 alone. Laboratory C used 800 µL lysis buffer supplemented with phenol:chloroform:isoamyl alcohol (25:24:1) and 100 µL 1× DNA/RNA Shield. Final nucleic acid eluate volumes were 150 µL, 200 µL, and 100 µL for Laboratories A, B, and C, respectively. Extracted nucleic acids were stored at −80°C until molecular analysis.

### RT-dPCR analysis of IAV assays

To support the quantitative comparability of IAV measurements across AUS-SWEEP collaboration, RT-dPCR was adopted because it enables absolute quantification without relying on standard curves, which can introduce quantification bias. Three RT-dPCR assays targeting the IAV matrix (M1) gene were evaluated: the Ward assay (Ward et al., 2004), a PathWest-modified Whiley and Sloots assay (Whiley and Sloots, 2005), and the US CDC IAV assay (US CDC, 2025). The PathWest modified assay incorporated an additional forward primer (i.e., F2) while retaining the original reverse primer and probe sequences with the aim of improving detection of circulating IAV strains. Hereafter, this assay is referred to as the modified Whiley and Sloots IAV assay. Primer and probe sequences for all three assays are provided in Supplementary Table ST1. RT-dPCR reactions were performed using the QIAcuity OneStep Advanced Probe Kit (Qiagen) on the QIAcuity Digital PCR System. Laboratory A and B performed the assays in simplex RT-dPCR format, whereas Lab C performed the assays in triplex format. All reactions used a 40 μL reaction volume containing 5 μL of RNA template. Primer and probe concentrations, thermocycling conditions, and settings are summarised in Supplementary Tables ST2-ST4. Each run included one no-template control (NTC) and one positive control. All samples were analysed as a single technical replicate. Fluorescence thresholds were determined using the automated thresholding function in the QIAcuity software.

### In-silico assessment of assay target compatibility

An in-silico assessment was conducted to evaluate the compatibility of the three IAV RT-dPCR assays with H3N2 and H1N1 viruses circulating in Oceania in 2026. The GISAID EpiFlu database was searched for all available human IAV sequences collected in Oceania from 1 January 2026 to the date of the search. H3N2 and H1N1 records with an available matrix (M) gene segment were included. Subtype and clade designations were obtained from GISAID. Of the 2,341 H3N2 records, 2,275 were assigned to clade 3C.2a1b.2a.2a.3a.1, including records with additional K or K 2 designations, and 66 had no clade assignment. Of the 1,761 H1N1 records, 1,721 were assigned to clade 6B.1A.5a.2a.1, one was assigned to clade 6B.1A.5a.2a, and 39 had no clade assignment. Primer and probe sequences from the Ward, modified Whiley and Sloots, and US CDC assays were compared with their corresponding binding sites in each M gene sequence. Each primer and probe was assessed separately, including alternative primers within an assay. Degenerate bases in an oligonucleotide were scored as matches when the reference nucleotide was represented by the corresponding IUPAC code. Comparisons with an ambiguous reference nucleotide or incomplete coverage of the binding site were classified as unresolved and excluded from the percentage denominator for that oligonucleotide. For each subtype and oligonucleotide, assessable sequences were classified by the number of mismatches (zero, one, two, or three or more). Counts are presented for each category, with percentages reported for perfect matches and for sequences with at least one mismatch (Supplementary Table ST5).

### QA/QC

To minimize contamination, sample concentration, nucleic acid extraction, reaction set up, and dPCR analysis were performed in designated areas within separate laboratory rooms. Runs were considered valid only when no amplification was observed in the NTC and all positive controls performed as expected. Samples were classified as positive when ≥1 positive partition was detected, provided that no positive partitions were observed in the corresponding NTC and extraction blank if one was included in the dPCR run. dPCR runs were considered valid when >20,000 accepted partitions were generated per sample. This binary detected/ND classification was retained for the detection analysis rather than assigning an arbitrary numerical concentration to ND results.

### Data and statistical analysis

For statistical analyses, data from the three participating laboratories were pooled to evaluate the overall differences in detection and quantification among the three IAV assays and increase the number of paired observations available for comparing assay performance. Within each laboratory, all three RT-dPCR assays were applied to the same wastewater sample extracts, allowing paired comparison between assays. The primary objective was to compare overall assay performance across the combined dataset rather than to assess differences among laboratories or catchment (WWTPs). We acknowledge that catchment-specific characteristics and laboratory-specific workflows may influence IAV detection and measured concentrations. However, direct comparison among catchments or laboratories were not undertaken as wastewater samples were not exchanged between participating laboratories. In addition, the laboratory specific samples sizes were limited (n = 30, 34, and 49 for Laboratories A, B, and C, respectively). These smaller subsets could have resulted in less precise and potentially unstable estimates of assay agreement and Cohen’s kappa. Pooling was considered appropriate because all three laboratories used the same dPCR instrument platform, reagents and plate format, providing consistency in the analytical platform. Pooling also increased the number of paired observations available for estimating overall agreement between assays.

To assess qualitative agreement among the Ward, modified Whiley and Sloots, and CDC IAV RT-dPCR assays, concentrations were converted to binary outcomes. Samples with detectable target concentrations were classified as positive, whereas samples reported as non-detect (ND) were classified as negative. Pairwise comparisons were performed between the three assays (Ward vs. modified Whiley and Sloots, Ward vs. CDC, and modified Whiley and Sloots vs. CDC) using 2 x 2 contingency tables of paired detection results. For each pair, discordant results were evaluated using an exact binomial test, equivalent to an exact McNemar-type comparison, to determine whether discordant pairs were distributed equally between the two possible directions under the null hypothesis of equal direction.

Qualitative agreement between assay pairs was further assessed using overall percent agreement (OPA), positive percent agreement (PPA), and negative percent agreement (NPA) and Cohen’s kappa coefficient (κ), which accounts for agreement expected by chance. OPA was calculated as the percentage of samples for which both assays returned the same qualitative result (positive or negative). For calculation of PPA and NPA, the second assay named in each pairwise comparison was specified as the comparator. PPA was calculated as the percentage of positive results for one assay that were also positive for the other assay, while NPA was calculated as the percentage of negative results for one assay that were also negative in the other assay. Because none of the assays was considered a diagnostic reference standard, PPA and NPA were interpreted as measures of pairwise agreement rather than diagnostic sensitivity or specificity. Cohen’s kappa was calculated from the corresponding 2 × 2 contingency tables to account for agreement expected by chance. Kappa values were interpreted according to the criteria of Landis and Koch, where κ values of 0.21-0.40 indicate fair agreement, 0.41-0.60 moderate agreement, 0.61-0.80 substantial agreement, and 0.81-1.00 almost perfect agreement. All analyses were used binary presence/absence data derived from the RT-dPCR results.

Quantitative comparisons among the three assays were performed using log_10_-transformed IAV concentrations. The overall three-assay comparison only included samples for which numerical concentration results were available for all three assays. Because measurements from the three assays were obtained from the same wastewater sample, samples were treated as matched observations and the assay was evaluated as the factor of interest. Where an overall assay effect was identified, Tukey-adjusted pairwise comparisons were performed between the three assay pairs. Mean differences and 95% confidence intervals on the log_10_ scale were back-transformed as 10^d to express differences between assays as concentration ratios or fold differences.

Association between quantitative results from individual assay pairs were assessed using Pearson correlation. Pearson correlation was performed on the original concentration scale to allow comparison with the initial analysis and on log_10_-transformed concentrations where appropriate. Pearson correlation was used to assess the strength and direction of the linear relationship between assay measurements, with statistical significance evaluated using a two-tailed test.

Quantitative agreement between assay pairs was assessed using Bland–Altman analysis of the log_10_-transformed concentrations. For each pairwise comparison, all samples with numerical results available for both assays were included, irrespective of whether a numerical result was available for the third assay. Bland–Altman analysis was used to assess the difference between paired measurements and identify potential systematic bias between assays.

Non-detect results were not assigned an arbitrary numerical concentration and were excluded from analyses requiring quantitative values. Because laboratory-specific analytical limits of detection (ALOD) and quantification (ALOQ) were not consistently available for all assays, substitution approaches were not used. Therefore, all paired numerical assay outputs were retained for the quantitative comparisons, including values below the nominal ALOD or ALOQ where applicable. These values were treated as observed assay outputs, not as evidence of validated detection sensitivity or quantitative accuracy below the established performance limits of each assay. Retaining these results allowed comparison of numerical outputs across assays while avoiding differential exclusion of low-level results based on non-comparable laboratory-specific ALOD and ALOQ. Accordingly, Pearson correlation and Bland–Altman analyses were interpreted as describing relationships and differences between assay outputs across the paired dataset, rather than validating quantitative performance below the established analytical detection sensitivity of individual assays. All statistical analyses were performed using GraphPad Prism (version 10.0.0) and Microsoft Excel (version 2610 Build 16.0.20527.20088). Statistical significance for Pearson correlation was assessed using a two-tailed test with an α level of 0.05, with adjustment for multiple pairwise comparisons where applicable.

## Results

### In-silico evaluation of assay compatibility with circulating H3N2 and H1N1 sequences

The in-silico assessment included 2,341 influenza A(H3N2) and 1,761 influenza A(H1N1) matrix gene sequence records from Oceania collected in 2026 (Supplementary Table ST5). A complete assay match required an exact match to the probe and to at least one forward and one reverse primer in the same sequence. Percentages were calculated among records with assessable binding sites for the oligonucleotide or assay reported. For IAV H3N2, the modified Whiley and Sloots assay had the highest proportion of complete matches (2,162/2,323, 93.1%). Its forward primer matched all 2,323 assessable sequences, and its probe matched 2,338 of 2,339. Reverse primer R1 matched 93.2% of assessable sequences, while R2 had no exact matches. For the US CDC assay, 92.9% of sequences matched at least one forward primer and 99.0% matched at least one reverse primer. The probe matched only 177 of 2,340 sequences (7.6%), and 177 of 2,339 (7.6%) had a complete assay match. The Ward reverse primer matched 98.9% of assessable sequences, but only four sequences matched the forward primer and none matched the probe. For IAV H1N1, yhe US CDC assay had the highest proportion of complete matches (1,743/1,760, 99.0%). Forward primer F1 matched 99.8% of assessable sequences, reverse primer R2 matched 99.1%, and the probe matched 99.7%. The modified Whiley and Sloots assay had complete matches in 1,723 of 1,757 sequences (98.1%). Its forward primer and probe matched 99.5% and 99.8% of assessable sequences, respectively. Reverse primer R2 matched 1,736 sequences and R1 matched two additional sequences, giving a combined reverse-primer match of 98.7% (1,738/1,761). The Ward probe matched 99.8% of assessable sequences, but only two sequences matched the forward primer and eight matched the reverse primer. None had a complete Ward assay match.

### QA/QC and PCR inhibition

No amplification was observed in the no-template controls across all assays. All positive controls resulted in positive detection, as expected. The number of accepted partitions exceeded >24,000 for all reactions, providing sufficient resolution for reliable target detection and quantification. Clear separation of positive and negative partitions was observed across all assays.

### Detection of influenza A virus (IAV) in wastewater

IAV was detected by all three participating laboratories, although the detection frequency varied between laboratories and assays. Overall, the US CDC assay showed the highest detection frequency, identifying IAV in 93 of 113 samples tested (82.3%), followed by the modified Whiley and Sloots assay, which detected IAV in 86 of 113 samples (76.1%). The Ward assay detected IAV in 50 of 113 samples (44.2%). For samples analysed by Laboratory A (n = 30), IAV was detected in 13 samples (43.3%) using the Ward assay, compared with 21 samples (70.0%) using the modified Whiley and Sloots assay and 26 samples (86.7%) using the US CDC assay. Thus, the US CDC assay identified IAV in substantially more samples than either the Ward or modified Whiley and Sloots assays.

In Laboratory B (*n* = 34), the Ward assay detected IAV in 14 samples (43.3%), compared with 33 samples (97.1%) for the modified Whiley and Sloots and US CDC assay detected IAV in all 34 samples tested (100%). Similarly, for Laboratory C (*n* = 49), IAV was detected in 23 samples (46.9%) using the Ward assay, 32 samples (65.3%) using the modified Whiley and Sloots assay, and 33 samples (67.3%) using the US CDC assay. Across the three laboratories, the US CDC assay consistently produced the highest or equivalent detection frequency. Compared with the Ward assay, the US CDC assay increased the overall detection frequency from 44.3% to 82.3%, while the modified Whiley and Sloots assay increased detection from 44.3% to 76.1%. The difference between the assays was most pronounced for Laboratory A, where detection increased from 43.3% with the Ward assay to 86.7% with the US CDC assay and Laboratory B, with detections increased from 41.2% to 97.1%. In contrast, the difference between the modified Whiley and Sloots and US CDC assays was smaller, particularly for Laboratory B, with only one out of 34 sample not detected with the modified Whiley and Sloots assay.

Pairwise analysis of discordant detection results showed a strong directional difference for Ward versus modified Whiley and Sloots, with 5 samples detected only by Ward compared with 41 detected only by modified Whiley and Sloots (exact two-sided p <0.001). A similar pattern was observed for Ward versus US CDC, with 1 sample detected only by Ward compared with 44 detected only by US CDC (p <0.001). In contrast, discordance between modified Whiley and Sloots and US CDC was not statistically significant, with five modified Whiley and Sloots-positive/US CDC-negative samples and 12 modified Whiley and Sloots-negative/US CDC-positive samples (p = 0.143).

Overall, these results indicate that the US CDC assay had the highest analytical detection frequency across the evaluated wastewater samples, followed by the modified Whiley and Sloots assay, while the Ward assay detected IAV less frequently. These differences may reflect a combination of assay performance, variation in circulating IAV strains, temporal differences in influenza activity across catchments, and laboratory-specific factors.

Qualitative agreement was highest between the modified Whiley and Sloots and US CDC assays, with an overall percent agreement (OPA) of 85.0%, positive percent agreement (PPA of 87.1%, negative percent agreement (NPA) of 75.0%, and and Cohen’s κ of 0.546, indicating moderate agreement. Agreement was lower for Ward versus modified Whiley and Sloots (OPA 59.3%, PPA 52.3%, NPA 81.5%, κ = 0.232; fair agreement) and Ward versus US CDC (OPA 60.2%, PPA 52.7%, NPA 95.0%, κ = 0.259; fair agreement). These results indicate substantially greater qualitative concordance between the modified Whiley and Sloots and US CDC assays than between either of these assays and the Ward assay.

### Quantification of IAV concentrations

Quantitative comparisons were restricted to samples with numerical concentration results available for the relevant assay comparison. Across samples that were positive by more than one assay, measured influenza A virus concentrations were generally comparable, typically falling within approximately 1 log_10_ GC/100 mL of each other. However, assay-specific differences were observed for some samples, with the US CDC assay frequently reporting higher concentrations than the Ward assay. Paired numerical results were available for 45 samples for Ward versus modified Whiley and Sloots, 49 for Ward versus US CDC, and 81 for modified Whiley and Sloots versus US CDC. Forty-five samples had numerical results for all three assays and were included in the matched three-assay comparison. Mean log_10_ IAV concentrations for these complete cases were 2.59, 2.76 and 2.91 log_10_ GC/100 mL for the Ward, modified Whiley and Sloots and US CDC assays, respectively. Mean concentrations differed significantly among assays (p <0.0001). Tukey-adjusted pairwise comparisons showed that modified Whiley and Sloots concentrations were approximately 1.48-fold higher than Ward (95% CI 1.08-2.03; adjusted p = 0.0109), US CDC concentrations were approximately 2.10-fold higher than Ward (95% CI 1.58-2.79; adjusted p <0.0001), and US CDC concentrations were approximately 1.42-fold higher than modified Whiley and Sloots (95% CI 1.12-1.80; adjusted p = 0.0026). These findings are also consistent with the Pearson correlation and Bland-Altman analyses, which demonstrated significant positive associations between assay measurements but also indicated systematic differences in quantification among assays.

The strongest agreement was observed between the CDC and modified Whiley and Sloots assays. Concentrations measured by these assays were positively correlated on both the original and log-transformed scales. On the original concentration scale, the relationship was strong (Pearson’s r = 0.76, p <0.0001) (Fig. 1). Following log_10_ transformation, the correlation remained significant but was weaker (Pearson’s r = 0.61, p <0.0001). The difference in correlation strength may reflect the distribution and relatively narrow range of concentrations observed in the paired dataset.

**Fig. 1.**
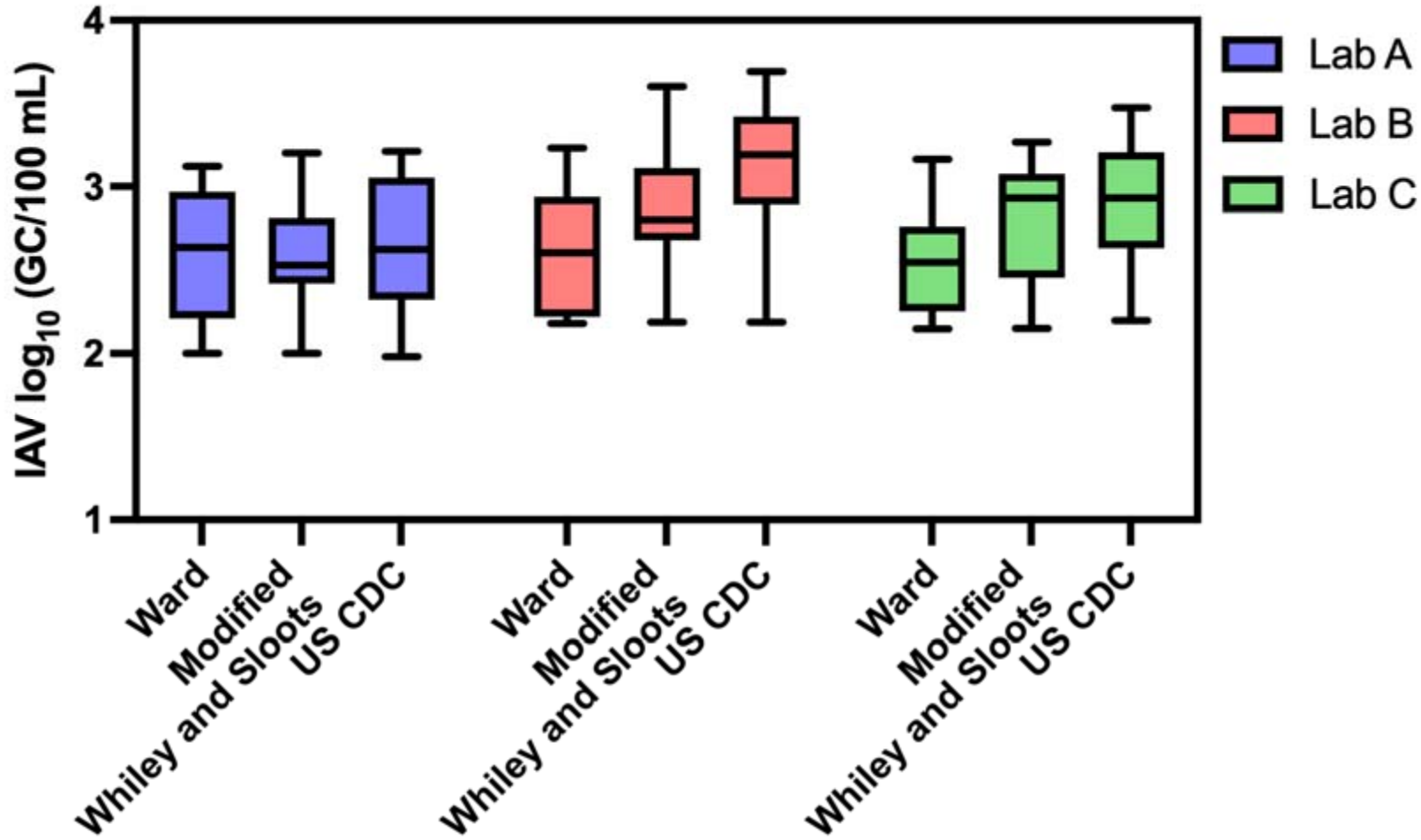
Quantifiable influenza A virus (IAV) concentrations (log_₁₀_ GC/100 mL) measured using the Ward, modified Whiley and Sloots, and US CDC dPCR assays across three participating laboratories (Laboratory A, Laboratory B and Laboratory C). Boxplots show the median, interquartile range and whiskers representing the data range. Only quantifiable results are included; non-detects and non-quantifiable results are excluded.

The Ward and CDC assays showed a significant positive association. For samples detected by both assays, log_10_-transformed concentrations were positively correlated (Pearson’s r = 0.68, p <0.0001). In contrast, the Ward and modified Whiley and Sloots assays showed a weaker relationship. Concentrations measured using the two assays were not significantly correlated on the original scale (Pearson’s r = 0.24, p = 0.11), but a significant positive correlation was observed following log_10_ transformation (Pearson’s r = 0.42, p = 0.0039).

Bland-Altman analysis demonstrated generally good agreement among the three RT-dPCR assays (Fig. 2). Comparison of the Ward and modified Whiley and Sloots assays showed a mean bias of 0.17 log_₁₀_ GC/100 mL, indicating that the modified Whiley and Sloots assay yielded slightly higher influenza A virus concentrations than the Ward assay on average. The 95% limits of agreement (LoA) ranged from −0.57 to 0.91 log₁₀ GC/100 mL. Comparison of the Ward and US CDC assays revealed a larger positive bias of 0.30 log_₁₀_ GC/100 mL, with 95% LoA ranging from −0.36 to 0.96 log_₁₀_ GC/100 mL, suggesting that the US CDC assay generally reported higher concentrations than the Ward assay. The smallest bias was observed between the modified Whiley and Sloots and US CDC assays (0.15 log_₁₀_ GC/100 mL), with corresponding 95% LoA of −0.47 to 0.77 log_₁₀_ GC/100 mL. Across all assay comparisons, most measurements fell within the LoA and no obvious concentration-dependent bias was observed, indicating acceptable agreement across the range of IAV concentrations evaluated.

**Fig. 2.**
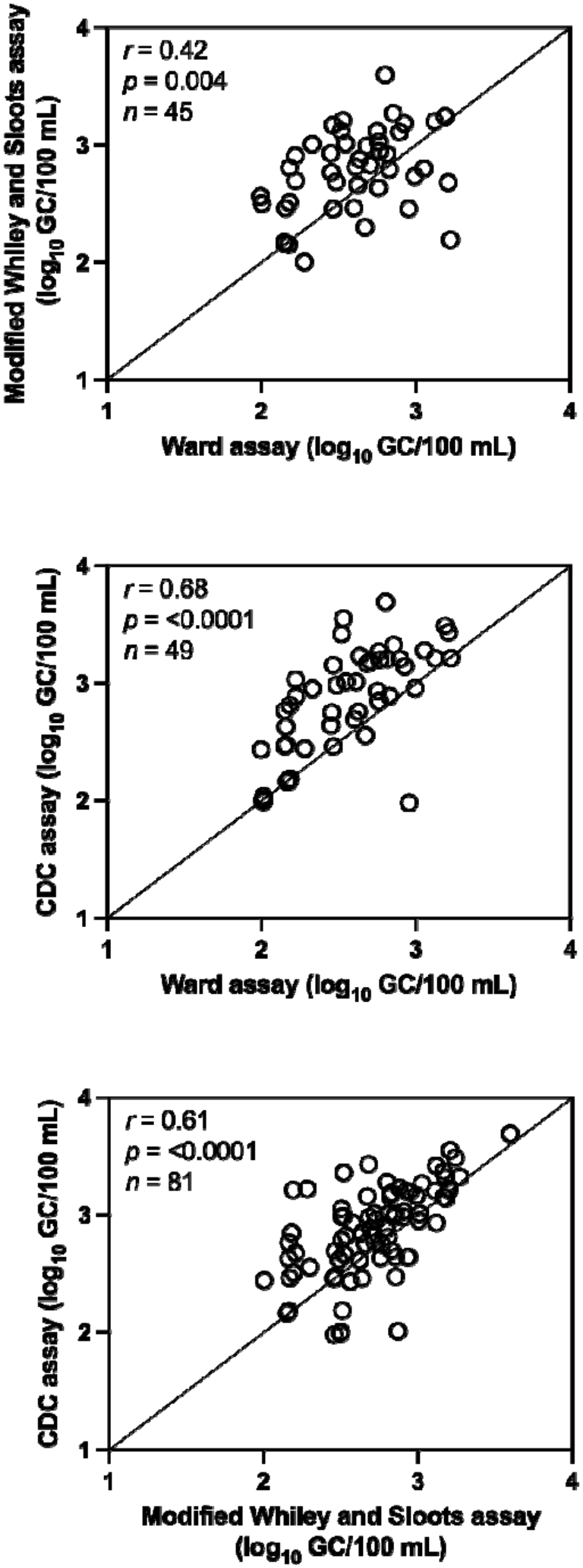
Pearson correlation analysis of influenza A virus (IAV) concentrations measured by different dPCR assays in wastewater samples. Ward versus modified Whiley and Sloots, Ward versus US CDC, and modified Whiley and Sloots versus US CDC. Scatter plots show the relationship between assay-specific quantification results, with Pearson’s correlation coefficient (r) and corresponding p-value indicating the strength and significance of linear association. Each point represents an individual wastewater sample. ND samples were excluded from correlation analyses.

**Fig. 3.**
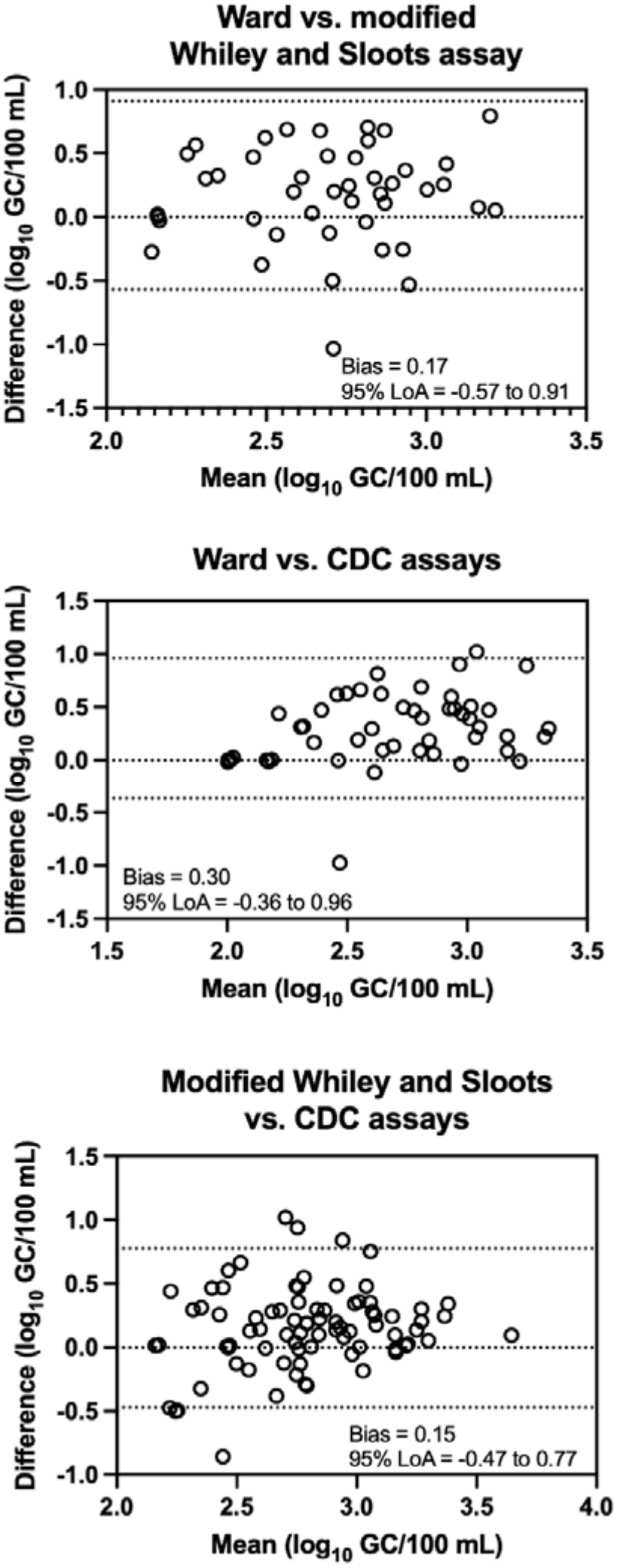
Bland–Altman plots comparing the agreement between three influenza A virus (IAV) RT-dPCR assays: Ward versus modified Whiley and Sloots, Ward versus US CDC, and modified Whiley and Sloots versus US CDC. Differences between paired measurements are plotted against their means, with concentrations expressed as log_₁₀_ genome copies (GC)/100 mL. Mean bias and 95% limits of agreement (LoA) are indicated in each plot.

## Discussion

The present study demonstrates that the performance of molecular assays for IAV detection and quantification in wastewater can differ substantially, even when the assays target the same genomic region and are evaluated using the same dPCR platform. Importantly, these differences should not be interpreted simply as evidence that one assay is universally superior. Rather, assay performance is influenced by several interacting factors, including primer and probe sequence compatibility, analytical performance with control materials, wastewater matrix characteristics, and the sample processing and extraction workflows used by individual laboratories. This distinction is particularly important when evaluating assays under conditions representative of their intended application, particularly for wastewater surveillance, where assays are required to detect low and variable concentrations of viral RNA in complex wastewater samples (Ahmed et al., 2022; do Nascimento et al., 2024; Geisller et al., 2025).

The observed differences in sequence compatibility between assays and viral subtypes highlight the importance of considering both primer and probe conservation when assessing assay inclusivity. In particular, high compatibility of individual primers does not necessarily translate into complete assay compatibility when mismatches occur within probe binding regions. The potential effects of primer and probe mismatches on influenza molecular assay performance have been recognised in clinical diagnostics, with previous studies demonstrating that sequence variation can influence assay sensitivity and that assays targeting the same virus may differ in analytical performance despite high in-silico coverage (Klungthong et al., 2010; Yang et al., 2011; Stellrecht, 2018). More recently, the CDC H3 subtyping assay was updated to address mutations affecting detection of contemporary H3N2 viruses, including subclade K (Shu et al., 2026). These findings reinforce the importance of periodically assessing primer and probe compatibility against contemporary viral sequences, particularly for molecular assays used in ongoing wastewater surveillance. However, in-silico mismatches alone do not establish reduced analytical sensitivity or detection failure, and their potential effects require experimental evaluation.

However, sequence compatibility does not necessarily translate directly into superior performance in field wastewater samples. A perfect primer or probe match indicates compatibility with the reference sequence examined but does not establish that an assay will have the highest amplification efficiency, lowest detection limit, or greatest ability to detect low concentrations of viral RNA in wastewater. Conversely, the presence of mismatches does not automatically indicate assay failure. Although primer and probe mismatches can influence amplification efficiency and quantification accuracy in qPCR, their effects in dPCR require separate consideration. As dPCR enables absolute quantification without relying on an external standard curve, differences in amplification efficiency do not necessarily translate directly into proportional errors in concentration estimates. However, sufficiently disruptive mismatches can reduce amplification or probe binding alter fluorescence amplitude, or prevent target detection in individual partitions, potentially affecting detection sensitivity and quantification. Their effects depend on factors such as mismatch position, particularly within the 3′ region of primers, the number of mismatches, surrounding sequence context and the characteristics of the oligonucleotides and amplification chemistry (Stadhouders et al., 2010; Lefever et al., 2013). Therefore, in-silico analysis should be regarded as a screening and risk-assessment tool rather than a substitute for empirical validation.

This distinction is particularly relevant when comparing analytical performance using synthetic control materials, such as gBlocks, with performance in wastewater. Synthetic DNA/RNA controls can assess amplification of defined sequence and are useful for evaluating analytical sensitivity, amplification behaviour and reproducibility under relatively clean conditions. However, they do not reproduce the challenges encountered in environmental samples. Wastewater contains a complex mixture of organic and inorganic substances, microorganisms, extracellular nucleic acids and other compounds that can affect viral recovery, RNA integrity, reverse transcription and amplification (Hata et al., 2015; Kantor et al., 2021; Kumblathan et al., 2021). Consequently, an assay that performs particularly well with a synthetic control does not necessarily perform equally well after the target has undergone concentration, extraction and amplification from wastewater.

The observed performance in wastewater reflects both the amount and integrity of amplifiable target recovered during processing and the performance of the assay reaction itself. Viral recovery, RNA degradation and co-extracted inhibitors may affect the assay results (Kantor et al., 2021; Pecson et al., 2021). Thus, apparent differences in assay sensitivity in wastewater should not automatically be attributed solely to differences in primer or probe design.

The wastewater results illustrate this complexity. In the present study, the CDC assay produced the highest detection frequency and showed the closest agreement with the modified Whiley and Sloots assay, whereas the Ward assay detected substantially fewer positive samples and showed weaker concordance with the other two assays. At first sight, this might appear inconsistent with the in-silico analysis, in which the modified Whiley and Sloots assay demonstrated the strongest overall sequence compatibility. However, this finding illustrates that an assay with excellent matching is not necessarily the assay that produces the highest detection frequency in naturally occurring wastewater samples.

Several mechanisms could contribute to assay discordance, particularly near the detection limit. Stochastic distribution of low numbers of target molecules can result in one assay producing detectable positive partitions while another produces none. Differences in reverse-transcription efficiency may also become consequential when only a small number of target molecules are present. In addition, target degradation or fragmentation in wastewater could affect assays differently depending on the location of the primers and probe within the target region (Twigg and Wenk, 2022; Scott et al., 2023; Van Poelvoorde et al., 2026). These mechanisms were not directly tested in this study and may not be apparent when testing intact synthetic DNA or other control materials.

The use of dPCR does not eliminate these issues. Although dPCR provides absolute quantification, detection close to the limit of detection remains inherently probabilistic (Huggett et al., 2013). A positive result in one assay and a ND in another does not, by itself, establish that the latter assay generated a false-negative result. In the absence of a perfect reference method for low-level wastewater samples, it is difficult to determine which assay represents the biological “truth” in every individual sample. For this reason, agreement statistics and detection frequencies should be interpreted as measures of comparative assay behaviour rather than definitive measures of diagnostic sensitivity or accuracy.

Another important consideration is that the participating laboratories used different sample-processing workflows and assay conditions. Although all laboratories used an AE concentration method, they differed in MgCl_2_ addition or acidification, membrane type and size, bead-beating conditions, extraction chemistry, extraction platform and final eluate volume. These differences can influence viral recovery, inhibitor removal and the concentration of amplifiable RNA entering the dPCR reaction (Akter et al., 2024; Antkiewicz et al., 2024). The MHV process control provided important information on whole-process recovery but could not distinguish all separate recovery and inhibition effects from assay-specific differences in amplification or detection. Thus, the present study cannot attribute all observed differences exclusively to assay design.

The laboratory-specific results further highlight the potential influence of epidemiological and methodological factors on assay detection patterns. Differences in influenza activity across states and sampling periods, together with variations in wastewater characteristics and laboratory-specific analytical conditions, may have contributed to the observed differences. Consequently, assay performance should be evaluated within the receiving laboratory’s workflow and local surveillance context. Because the samples were not exchanged among the participating laboratories, these factors could not be separated. Consequently, transferring an assay between laboratories should not be regarded as a purely procedural exercise. Its performance needs to be assessed within the receiving laboratories own workflow.

These findings therefore should not be used to establish a universal hierarchy of IAV assays for wastewater surveillance. In particular, the lower detection frequency of the modified Whiley and Sloots assay relative to the US CDC assay in this study does not establish that it is unsuitable or inferior for other applications. Its performance could differ with another laboratory, extraction method, wastewater matrix, viral population or analytical configuration. Similarly, the higher detection frequency observed with the CDC assay does not establish that it will always be the most sensitive assay under all conditions. The appropriate interpretation is that, under the conditions evaluated here, the assays showed different patterns of detection and agreement.

This distinction is important because assay selection in environmental surveillance often occurs under practical constraints. Laboratories may already have established extraction methods, instruments, QA/QC and historical datasets. An assay transition could therefore introduce an artificial shift in surveillance data, complicating interpretation of temporal trends as well as additional validation requirements. Rather than prescribing a single assay, a more useful approach is to provide laboratories with a framework for assessing whether an assay is fit for their intended purpose and analytical workflow.

Such due diligence should ideally occur at several levels. First, laboratories should assess primer and probe compatibility against contemporary and relevant viral sequences and periodically repeat this analysis as the virus evolves. Second, analytical performance should be examined using appropriate positive controls or synthetic materials, including low-concentration targets where possible. Third, assays should be evaluated using representative wastewater samples to assess matrix effects, inhibition and practical detection capability. Finally, performance should be considered in the context of the complete laboratory workflow, including concentration, extraction, reverse transcription, amplification and data analysis. Where feasible, naturally positive samples and independent assays can provide additional evidence of robustness (Freddi et al., 2026).

Several limitations should be acknowledged. Several limitations should be acknowledged. Although the in-silico assessment included contemporary H3N2 and H1N1 sequences from Oceania, it was restricted to sequences available in 2026 and therefore may not capture the full genetic diversity of IAV or future circulating variants. The wastewater samples were collected across different jurisdictions and were processed using laboratory-specific workflows, which reflects real-world practice but also limits the ability to isolate the contribution of individual assay components. In addition, a single technical replicate was analysed for each sample, restricting assessment of repeatability near the detection limit. and the study was not designed to establish an absolute limit of detection or diagnostic sensitivity for each assay in wastewater. Quantitative comparisons included only samples with numerical results the relevant assays, which may introduce selection bias limit generalisability low-concentration samples. Repeated sampling within catchments may also introduce dependence among observations that should be considered when interpreting statistical precision. These limitations reinforce the need to interpret the findings as comparative evidence of assay performance under the evaluated operational conditions rather than a definitive ranking of analytical sensitivity.

## Conclusions

This study demonstrates that RT-dPCR assay selection can influence the detection and quantification of IAV in wastewater. Overall, the study highlights the importance of evaluating molecular assays in the context of their intended application and complete workflow. In-silico sequence assessment and analytical testing using synthetic controls provide valuable information, but neither alone can reliably predict assay performance on actual wastewater samples These findings emphasise the importance of evaluating assay performance using representative wastewater samples and considering the complete analytical workflow. Assay selection should be informed by sequence compatibility, analytical performance and empirical evaluation under the intended operating conditions. These findings provide practical evidence to support timely, evidence-based assay selection and greater harmonisation of IAV testing across laboratories participating in the Australian National Wastewater Surveillance Program (NWSP).

For longitudinal wastewater surveillance, parallel testing and assessment of quantitative comparability are particularly important when introducing or replacing assays to minimise discontinuities in surveillance data. Furthermore, planned periodic reviews of assay performance are essential, particularly following significant genetic or antigenic changes in circulating influenza viruses or when persistent discrepancies emerge between wastewater and clinical surveillance trends. Thus, the objective of this work is not to prescribe which assay laboratories should use, but to encourage a transparent and evidence-based approach to assay selection and validation. Laboratories should undertake similar evaluations using their own workflows, wastewater matrices and surveillance objectives. This approach provides a more defensible basis for wastewater surveillance than selecting an assay solely based on sequence compatibility, analytical control performance or results obtained in another laboratory.

## Data Availability

All data produced in the present work are contained in the manuscript

## Acknowledgements

The authors acknowledge the Australian Centre for Disease Control (CDC) which enabled sample collection and analysis through the Australian National Wastewater Surveillance Program (NWSP), which supported this method optimisation study.

The authors also acknowledge the AUS-SWEEP (Australian Surveillance of Wastewater for Endemic and Epidemic Pathogens) Collaboration and its Sample Processing and PCR Technical Working Group for their contributions to wastewater surveillance activities and associated discussions supporting this work. The authors further acknowledge the utilities, participating institutions and laboratories involved in sample collection and analysis.

