## Supplementary Tables ST1-ST6 for "Does RT-dPCR Assay Choice Matter for Influenza A Virus Detection in Wastewater?"

### ^1^School of Civil and Environmental Engineering, Queensland University of Technology, Gardens Point, QLD 4000, Australia

### ^2^Promoting Health4All Pty Ltd., Bundoora, VIC 3038, Australia

^3^Sydney Water, 1 Smith Street, Parramatta, NSW 2150, Australia

^4^Department of Microbiology, PathWest Laboratory Medicine WA, Nedlands, Australia

^5^South Australia Water Corporation, Australian Water Quality Centre, 250 Victoria Square, Adelaide, SA 5000, Australia

***Corresponding author.** Warish Ahmed. E-mail address: [w.ahmed@qut.edu.au](mailto:w.ahmed@qut.edu.au)

**Supplementary Table ST1:** Primer and probe sequences of the three-influenza A virus (IAV) RT-dPCR assays evaluated for wastewater surveillance

| Assays | Target gene (assay format) | Oligonucleotide sequence (5’-3’) | References |
| --- | --- | --- | --- |
| Ward | M1 (simplex and triplex) | F: AAG ACC AAT CCT GTC ACC TCT GA  R: CAA AGC GTC TAC GCT GCA GTC C  P: TTT GTG TTC ACG CTC ACC GT | Ward et al., 2004 |
| Modified Whiley and Sloots | M1 (simplex and triplex) | F: CTT CTW ACC GAG GTC GAA ACG TA  R1: GGT GAC AGR ATT GGT CTT GTC TTT A  R2: GGT GAC AAG ATT GGT CTT GTC TTT A  P: TCA GGC CCC CTC AAA GCC GAG | Whiley and Sloots, 2005 (modified by PathWest) |
| US CDC | M1 (simplex and triplex) | F1: CAA GAC CAA TCY TGT CAC CTC TGA C  F2: CAA GAC CAA TYC TGT CAC CTY TGA C  R1: GCA TTY TGG ACA AAV CGT CTA CG  R2: GCA TTT TGG ATA AAG CGT CTA CG  P: TGC AGT CCT CGC TCA CTG GGC ACG | US CDC 2025 (https://www.cdc.gov/flu/php/laboratories/influenza-sars-cov-2-multiplex-assay.html) |

F: Forward primer; R: Reverse primer; P: Probe

**Supplementary Table ST2:** Primer and probe concentration, RT-dPCR cycling conditions, and analytical settings for three influenza A virus (IAV) assays evaluated in Laboratory A

| Parameter | Ward assay | Modified Whiley and Sloots assay | | US CDC 2025 |
| --- | --- | --- | --- | --- |
| Assay format | Simplex | Simplex | | Simplex |
| Forward Primer concentration | F: 400 nM | F: 400 nM | | F1: 400 nM  F2: 400 nM |
| Reverse Primer concentration | R: 400 nM | F1: 400 nM  F2: 400 nM | | R1: 400 nM  R2: 400 nM |
| Probe concentration | P: 200 nM | P: 200 nM | | P: 200 nM |
| Probe fluorophore-quencher | FAM-BHQ1 | FAM-BHQ1 | | FAM/ZEN/3IABkFQ |
| Master mix | QIAcuity OneStep Advanced Probe Kit | QIAcuity OneStep Advanced Probe Kit | | QIAcuity OneStep Advanced Probe Kit |
| Template volume | 5 µL | 5 µL | | 5 µL |
| Reaction volume | 40 µL | 40 µL | | 40 µL |
| Cycling conditions | 50°C for 40 min; 95°C for 2 min; 45 cycles of 95°C for 5 s, 57°C for 1 min | 50°C for 40 min; 95°C for 2 min; 45 cycles of 95°C for 15 s, 60°C for 1 min | | 50°C for 40 min; 95°C for 10 min; 45 cycles of 95°C for 15 s, 60°C for 1 min |
| Instrument | QIAcuity | QIAcuity | | QIAcuity |
| QIAcuity Nanoplate | 26K 24-well (cat. No. 250001 | 26K 24-well (cat. No. 250001 | | 26K 24-well (cat. No. 250001 |
| Technical replicates | 1 | 1 | | 1 |
| Positive control | 1 | 1 | 1 | |
| No template control | 1 | 1 | 1 | |
| Detection threshold/criteria | Automated | Automated | Automated | |

**Supplementary Table ST3:** Primer and probe concentration, RT-dPCR cycling conditions, and analytical settings for three influenza A virus (IAV) assays evaluated in Laboratory B

| Parameter | Ward assay | Modified Whiley and Sloots assay | | US CDC assay |
| --- | --- | --- | --- | --- |
| Assay format | Simplex | Simplex | | Simplex |
| Forward Primer concentration | F: 400 | F: 400 | | F1: 400  F2: 400 |
| Reverse Primer concentration | R: 400 | R1: 400  R2: 400 | | R1: 600  R2: 200 |
| Probe concentration | P: 200 | P: 120 | | P: 200 |
| Probe fluorophore/quencher | FAM-BHQ1 | FAM-BHQ1 | | FAM/ZEN/3IABkFQ |
| Master mix | QIAcuity OneStep Advanced Probe Kit | QIAcuity OneStep Advanced Probe Kit | | QIAcuity OneStep Advanced Probe Kit |
| Template volume | 5 µL | 5 µL | | 5 µL |
| Reaction volume | 40 µL | 40 µL | | 40 µL |
| Cycling conditions | 50°C for 40 min; 95°C for 2 min; 45 cycles of 95°C for 5 s, 57°C for 1 min | 50°C for 10 min; 96°C for 10 min; 50 cycles of 96°C for 15 s, 59°C for 1 min | | 50°C for 40 min; 95°C for 10 min; 45 cycles of 95°C for 15 s, 55°C for 30 s |
| Instrument | QIAcuity | QIAcuity | | QIAcuity |
| QIAcuity Nanoplate | 26K 24-well (cat. No. 250001) | 26K 24-well (cat. No. 250001) | | 26K 24-well (cat. No. 250001) |
| Technical replicates | 1 | 1 | | 1 |
| Positive control | 1 | 1 | | 1 |
| No template control | 1 | 1 | 1 | |
| Detection threshold/criteria | Automated | Automated | Automated | |

**Supplementary Table ST4:** Primer and probe concentration, RT-dPCR cycling conditions, and analytical settings for three influenza A virus (IAV) assays evaluated in Laboratory C

| Parameter | Ward assay | Modified Whiley and Sloots t assay | | US CDC assay |
| --- | --- | --- | --- | --- |
| Assay format | Triplex | Triplex | | Triplex |
| Forward Primer concentration | F: 400 nM | F: 400 nM | | F1: 400 nM  F2: 400 nM |
| Reverse Primer concentration | R: 400 nM | R1: 400 nM  R2: 400 nM | | R1: 600 nM  R2: 200 nM |
| Probe concentration | P: 200 nM | P: 200 nM | | P: 200 nM |
| Probe fluorophore/quencher | FAM-3IABkFQ | FAM-MGBQ | | FAM-MGBQ |
| Master mix | QIAcuity OneStep Advanced Probe Kit | QIAcuity OneStep Advanced Probe Kit | QIAcuity OneStep Advanced Probe Kit | |
| Template volume | 5 µL | 5 µL | 5 µL | |
| Reaction volume | 40 µL | 40 µL | 40 µL | |
| Cycling conditions | 50°C for 40 min; 95°C for 2 min; 40 cycles of 95°C for 5 s, 55°C for 30 s, 60°C for 30 s | 50°C for 40 min; 95°C for 2 min; 40 cycles of 95°C for 5 s, 55°C for 30 s, 60°C for 30 s | 50°C for 40 min; 95°C for 2 min; 40 cycles of 95°C for 5 s, 55°C for 30 s, 60°C for 30 s | |
| Instrument | QIAcuity | QIAcuity | QIAcuity | |
| Technical replicates | 1 | 1 | 1 | |
| Positive control | 1 | 1 | 1 | |
| No template control | 1 | 1 | 1 | |
| Detection threshold/criteria | Automated fluorescence thresholding with manual adjustment where necessary | Automated fluorescence thresholding with manual adjustment where necessary | Automated fluorescence thresholding with manual adjustment where necessary | |

**Supplementary Table ST5:** In silico compatibility of primers and probes from three influenza A virus RT-dPCR assays with 4,102 matrix gene sequence records from Oceania collected in 2026, by subtype.

A. **Influenza A(H1N1) (1,761 records)**

| **Assay** | **Oligonucleotide sequence (5′–3′)** | **Length (nt)** | **Assessed (n)** | **Perfect match (n)** | **1 mismatch (n)** | **2 mismatches (n)** | **≥3 mismatches (n)** | **Any mismatch (n)** | **Perfect match (%)** | **Any mismatch (%)** |
| --- | --- | --- | --- | --- | --- | --- | --- | --- | --- | --- |
| Ward | F: AAGACCAATCCTGTCACCTCTGA | 23 | 1,761 | 2 | 1,755 | 4 | 0 | 1,759 | 0.1 | 99.9 |
|  | R: CAAAGCGTCTACGCTGCAGTCC | 22 | 1,761 | 8 | 1,735 | 18 | 0 | 1,753 | 0.5 | 99.5 |
|  | P: TTTGTGTTCACGCTCACCGT | 20 | 1,760 | 1,757 | 3 | 0 | 0 | 3 | 99.8 | 0.2 |
| Modified Whiley and Sloots | F: CTTCTWACCGAGGTCGAAACGTA | 23 | 1,757 | 1,749 | 8 | 0 | 0 | 8 | 99.5 | 0.5 |
|  | R1: GGTGACAGRATTGGTCTTGTCTTTA | 25 | 1,761 | 2 | 1,736 | 23 | 0 | 1,759 | 0.1 | 99.9 |
|  | R2: GGTGACAAGATTGGTCTTGTCTTTA | 25 | 1,761 | 1,736 | 25 | 0 | 0 | 25 | 98.6 | 1.4 |
|  | P: TCAGGCCCCCTCAAAGCCGAG | 21 | 1,761 | 1,758 | 3 | 0 | 0 | 3 | 99.8 | 0.2 |
| US CDC | F1: CAAGACCAATCYTGTCACCTCTGAC | 25 | 1,760 | 1,756 | 4 | 0 | 0 | 4 | 99.8 | 0.2 |
|  | F2: CAAGACCAATYCTGTCACCTYTGAC | 25 | 1,760 | 2 | 1,754 | 4 | 0 | 1,758 | 0.1 | 99.9 |
|  | R1: GCATTYTGGACAAAVCGTCTACG | 23 | 1,761 | 8 | 1,752 | 1 | 0 | 1,753 | 0.5 | 99.5 |
|  | R2: GCATTTTGGATAAAGCGTCTACG | 23 | 1,761 | 1,745 | 16 | 0 | 0 | 16 | 99.1 | 0.9 |
|  | P: TGCAGTCCTCGCTCACTGGGCACG | 24 | 1,761 | 1,756 | 5 | 0 | 0 | 5 | 99.7 | 0.3 |

B. **Influenza A(H3N2) (2,341 records)**

| **Assay** | **Oligonucleotide sequence (5′–3′)** | **Length (nt)** | **Assessed (n)** | **Perfect match (n)** | **1 mismatch (n)** | **2 mismatches (n)** | **≥3 mismatches (n)** | **Any mismatch (n)** | **Perfect match (%)** | **Any mismatch (%)** |
| --- | --- | --- | --- | --- | --- | --- | --- | --- | --- | --- |
| Ward | F: AAGACCAATCCTGTCACCTCTGA | 23 | 2,341 | 4 | 0 | 2,170 | 167 | 2,337 | 0.2 | 99.8 |
|  | R: CAAAGCGTCTACGCTGCAGTCC | 22 | 2,339 | 2,314 | 25 | 0 | 0 | 25 | 98.9 | 1.1 |
|  | P: TTTGTGTTCACGCTCACCGT | 20 | 2,341 | 0 | 2,338 | 3 | 0 | 2,341 | 0.0 | 100.0 |
| Modified Whiley and Sloots | F: CTTCTWACCGAGGTCGAAACGTA | 23 | 2,323 | 2,323 | 0 | 0 | 0 | 0 | 100.0 | 0.0 |
|  | R1: GGTGACAGRATTGGTCTTGTCTTTA | 25 | 2,340 | 2,180 | 159 | 1 | 0 | 160 | 93.2 | 6.8 |
|  | R2: GGTGACAAGATTGGTCTTGTCTTTA | 25 | 2,340 | 0 | 4 | 2,176 | 160 | 2,340 | 0.0 | 100.0 |
|  | P: TCAGGCCCCCTCAAAGCCGAG | 21 | 2,339 | 2,338 | 1 | 0 | 0 | 1 | 100.0 | 0.0 |
| US CDC | F1: CAAGACCAATCYTGTCACCTCTGAC | 25 | 2,341 | 4 | 0 | 2,170 | 167 | 2,337 | 0.2 | 99.8 |
|  | F2: CAAGACCAATYCTGTCACCTYTGAC | 25 | 2,341 | 2,174 | 166 | 1 | 0 | 167 | 92.9 | 7.1 |
|  | R1: GCATTYTGGACAAAVCGTCTACG | 23 | 2,339 | 2,314 | 25 | 0 | 0 | 25 | 98.9 | 1.1 |
|  | R2: GCATTTTGGATAAAGCGTCTACG | 23 | 2,339 | 1 | 2,284 | 54 | 0 | 2,338 | 0.0 | 100.0 |
|  | P: TGCAGTCCTCGCTCACTGGGCACG | 24 | 2,340 | 177 | 2,159 | 4 | 0 | 2,163 | 7.6 | 92.4 |

**Supplementary Table ST6:** Influenza A virus (IAV) concentrations in wastewater samples measured by three RT-dPCR assays across three laboratories

| Laboratories | Sampling ID | Sampling dates | IAV concentrations (log_10_ GC/100 mL) | | |
| --- | --- | --- | --- | --- | --- |
|  |  |  | Ward assay | Modified Whiley and Sloots assay | US CDC assay |
| Laboratory A | ELA1 | 10/06/2026 | 2.67 | 2.30 | 2.56 |
|  | ELA2 | 17/06/2026 | 2.27 | 2.00 | 2.44 |
|  | ELA3 | 24/06/2026 | ND | ND | 1.96 |
|  | ELA4 | 01/07/2026 | ND | ND | 2.46 |
|  | CB1 | 30/06/2026 | ND | ND | 2.29 |
|  | LOG1 | 07/07/2026 | ND | 2.01 | ND |
|  | CB2 | 07/07/2026 | ND | ND | ND |
|  | ELA5 | 08/07/2026 | ND | 2.87 | 2.01 |
|  | CB3 | 14/07/2026 | ND | ND | ND |
|  | ELA6 | 15/07/2026 | 2.01 | ND | 2.04 |
|  | LOG2 | 15/07/2026 | 2.01 | ND | 2.01 |
|  | CN1 | 15/07/2026 | ND | 2.28 | 3.22 |
|  | CS1 | 15/07/2026 | ND | 2.72 | 2.76 |
|  | LUG1 | 20/07/2026 | ND | ND | 2.03 |
|  | CB4 | 21/07/2026 | ND | 2.03 | ND |
|  | LOG3 | 21/07/2026 | 2.00 | 2.50 | 2.00 |
|  | ELA7 | 22/07/2026 | ND | 2.62 | 2.62 |
|  | GOO1 | 22/07/2026 | 2.01 | ND | 1.99 |
|  | OX1 | 23/07/2026 | ND | 2.50 | 1.99 |
|  | CS2 | 22/07/2026 | ND | 2.86 | 2.47 |
|  | CN2 | 22/07/2026 | ND | 2.85 | 2.98 |
|  | GIB3 | 05/08/2026 | 2.99 | 2.73 | 2.96 |
|  | LUG3 | 05/08/2026 | 2.61 | 2.81 | 3.01 |
|  | CB7 | 11/08/2026 | 1.99 | 2.56 | 2.43 |
|  | LOG6 | 12/08/2026 | 2.95 | 2.46 | 1.98 |
|  | ELA10 | 12/08/2026 | 3.12 | 3.20 | 3.21 |
|  | GOO4 | 10/08/2026 | ND | 2.58 | 2.93 |
|  | OX4 | 10/08/2026 | 2.70 | 2.83 | 3.19 |
|  | CS5 | 12/08/2026 | ND | 2.49 | 2.62 |
|  | CN5 | 12/08/2026 | 2.60 | 2.46 | 2.69 |
| Laboratory B | LP | 06/07/2026 | ND | 2.52 | 3.36 |
|  | WG | 05/07/2026 | ND | 2.72 | 3.01 |
|  | QH | 08/07/2026 | ND | 2.82 | 3.16 |
|  | BN | 10/07/2026 | ND | 2.52 | 2.99 |
|  | WG | 11/07/2026 | ND | 2.54 | 2.83 |
|  | LP | 14/07/2026 | 2.22 | 2.70 | 2.89 |
|  | QH | 14/07/2026 | ND | 2.91 | 2.99 |
|  | BB | 15/07/2026 | ND | 2.71 | 2.82 |
|  | BN | 16/07/2026 | ND | ND | 2.52 |
|  | WG | 17/07/2026 | ND | 2.51 | 2.99 |
|  | QH | 20/07/2026 | ND | 2.21 | 2.68 |
|  | LP | 21/07/2026 | ND | 2.51 | 3.05 |
|  | BN | 22/07/2026 | ND | 2.83 | 2.70 |
|  | BB | 22/07/2026 | 2.22 | 2.91 | 3.03 |
|  | WG | 23/07/2026 | ND | 2.51 | 2.79 |
|  | QH | 26/07/2026 | ND | 2.70 | 2.89 |
|  | BN | 28/07/2026 | 2.18 | 2.51 | 2.19 |
|  | BB | 28/07/2026 | ND | 3.20 | 3.23 |
|  | WG | 29/07/2026 | 2.69 | 3.17 | 3.37 |
|  | LP | 29/07/2026 | 2.48 | 2.68 | 2.98 |
|  | QH | 01/08/2026 | 2.18 | 2.81 | 2.81 |
|  | BN | 03/08/2026 | ND | 2.20 | 2.51 |
|  | BB | 05/08/2026 | ND | 3.18 | 3.32 |
|  | LP | 05/08/2026 | 2.51 | 3.12 | 3.42 |
|  | WG | 05/08/2026 | ND | 2.67 | 3.16 |
|  | QH | 07/08/2026 | 3.21 | 2.68 | 3.43 |
|  | BN | 09/08/2026 | ND | 2.52 | 2.67 |
|  | WG | 10/08/2026 | 2.52 | 3.21 | 3.55 |
|  | TW | 11/08/2026 | 3.22 | 2.19 | 3.21 |
|  | LP | 12/08/2026 | 3.05 | 2.80 | 3.28 |
|  | BB | 12/08/2026 | 2.82 | 2.79 | 2.89 |
|  | QH | 13/08/2026 | 2.89 | 3.11 | 3.21 |
|  | BN | 15/08/2026 | 2.68 | 2.99 | 3.17 |
|  | WG | 15/08/2026 | 2.80 | 3.60 | 3.69 |
| Laboratory C | BASR5 | 30/06/2026 | ND | ND | ND |
|  | BASR6 | 06/07/2026 | ND | ND | 2.45 |
|  | BASR7 | 15/07/2026 | 2.17 | 2.15 | 2.17 |
|  | BASR8 | 21/07/2026 | ND | ND | 2.47 |
|  | BASR9 | 28/07/2026 | ND | ND | 2.64 |
|  | BASR10 | 04/08/2026 | 2.15 | 2.16 | 2.76 |
|  | BASR11 | 11/08/2026 | 2.62 | 2.66 | 2.76 |
|  | BASR12 | 18/08/2026 | ND | 2.85 | 3.01 |
|  | BASR13 | 25/08/2026 | 2.92 | 3.18 | 3.14 |
|  | BASR14 | 01/09/2026 | 2.46 | 2.45 | 2.46 |
|  | CB5 | 01/07/2026 | ND | 2.16 | ND |
|  | CB6 | 07/07/2026 | 2.46 | ND | ND |
|  | CB7 | 14/07/2026 | ND | ND | ND |
|  | CB8 | 21/07/2026 | 2.32 | 3.01 | 2.95 |
|  | CB9 | 28/07/2026 | 2.81 | 2.93 | 3.21 |
|  | CB10 | 04/08/2026 | 2.54 | 3.01 | 3.01 |
|  | CB11 | 11/08/2026 | 2.63 | 2.88 | 3.23 |
|  | CB12 | 18/08/2026 | 2.67 | 2.64 | 2.85 |
|  | CB13 | 25/08/2026 | 2.76 | 3.03 | 3.27 |
|  | CB14 | 01/09/2026 | 2.85 | 3.27 | 3.33 |
|  | G5 | 30/06/2026 | ND | 2.16 | 2.18 |
|  | G6 | 07/07/2026 | 2.14 | 2.17 | 2.46 |
|  | G7 | 14/07/2026 | 2.45 | 2.77 | 2.75 |
|  | G8 | 21/07/2026 | ND | 2.18 | 2.85 |
|  | G9 | 28/07/2026 | 2.45 | 2.93 | 2.64 |
|  | G10-1 | 04/08/2026 | 2.15 | 2.46 | 2.48 |
|  | G11 | 11/08/2026 | 2.46 | 3.17 | 3.15 |
|  | G12 | 18/08/2026 | 2.75 | 3.12 | 2.93 |
|  | G13 | 24/08/2026 | 2.76 | 2.95 | 3.20 |
|  | G14 | 01/09/2026 | 3.19 | 3.24 | 3.49 |
|  | MG5 | 30/06/2026 | ND | ND | ND |
|  | MG6 | 07/07/2026 | ND | ND | ND |
|  | MG7 | 14/07/2026 | ND | ND | ND |
|  | MG8 | 21/07/2026 | ND | ND | ND |
|  | MG9 | 28/07/2026 | ND | ND | ND |
|  | MG10-1 | 03/08/2026 | ND | 2.47 | 2.46 |
|  | MG11 | 10/08/2026 | ND | 2.76 | 2.63 |
|  | MG12 | 18/08/2026 | ND | 2.94 | 2.64 |
|  | MG13 | 25/08/2026 | ND | 2.86 | 2.64 |
|  | MG14 | 01/09/2026 | 2.15 | 2.16 | 2.77 |
|  | W5-1 | 30/06/2026 | ND | ND | ND |
|  | W6 | 07/07/2026 | ND | ND | ND |
|  | W8 | 21/07/2026 | ND | ND | ND |
|  | W9 | 28/07/2026 | ND | 2.16 | ND |
|  | W10-1 | 04/08/2026 | ND | 2.64 | 2.46 |
|  | W11-L | 11/08/2026 | ND | ND | ND |
|  | W12 | 18/08/2026 | ND | ND | ND |
|  | W13 | 25/08/2026 | 2.16 | ND | 2.16 |
|  | W14 | 01/09/2026 | ND | 2.17 | ND |

ND: not detected and were not assigned numerical concentration
